# Real-World Impact of Nirsevimab Immunisation in Its First Season in Sweden: A Retrospective Single-Centre Study of RSV-Associated Hospitalisations in Infants in Gothenburg

**DOI:** 10.64898/2026.12.22.26371237

**Authors:** Andreas Sparud, Samuel Videholm, Magnus Lindh, Samuel Rhedin, Joanna Said, Kristina Elfving

## Abstract

**Objective:** To compare respiratory syncytial virus (RSV)-positive and RSV-negative hospital episodes among infants in the first nirsevimab immunisation season in Sweden with the two preceding seasons.

**Design:** Retrospective, descriptive single-centre study based on medical record review.

**Setting:** Queen Silvia Children’s Hospital, Gothenburg, Sweden, September–May, 2023/24 to 2025/26.

**Patients:** Infants <12 months admitted via the emergency department with acute respiratory tract infection.

**Interventions:** Nirsevimab immunisation from 2025/26 for infants at high risk of severe RSV disease or born from 10 September 2025, without catch-up for healthy infants born earlier.

**Main outcome measures:** RSV-positive and RSV-negative clinical episodes per season, with RSV-positive episodes compared post hoc by negative binomial regression; patient characteristics; clinical course.

**Results:** We included 957 episodes in 889 infants. RSV-positive episodes were 72% fewer in 2025/26 than the pre-implementation mean (38 vs 134; rate ratio 0.28, 95% CI 0.18–0.45; p<0.001), whereas RSV-negative episodes were 9.3% fewer. The proportion RSV-positive among tested episodes was 20% vs 44% (p<0.001), whereas regional positivity among all PCR-tested individuals changed little (4.1% vs 4.8%; p<0.001). Among RSV-positive episodes in 2025/26, none required intensive care (vs 5.2%; p=0.3), and tube feeding was less frequent (19% vs 41%; p=0.02). Infants admitted in 2025/26 more often had an underlying medical condition (16% vs 9.4%; p=0.009). All 12 infants with breakthrough episodes were immunised in their first week of life.

**Conclusions:** In the first nirsevimab immunisation season, RSV-positive hospital episodes were substantially fewer despite continued regional circulation, whereas RSV-negative episodes were largely unchanged, suggesting an RSV-specific decrease.

**KEY MESSAGES:** *What is already known on this topic:* Nirsevimab has shown high efficacy in randomised trials and marked reductions in RSV hospitalisations among infants in real-world studies from other countries. Population impact depends on how effectively an immunisation programme reaches its target groups.

*What this study adds:* This is the first study of the real-world impact of nirsevimab in Sweden: in the first immunisation season, RSV-positive hospital episodes in infants were 72% fewer than the mean of the two preceding seasons, while RSV-negative episodes were largely unchanged and RSV continued to circulate regionally. None of the 38 RSV-positive episodes in the immunisation season required intensive care, compared with 5.2% in the preceding seasons. Infants admitted in the immunisation season were older and more likely to have underlying medical conditions, and all breakthrough episodes occurred in previously healthy infants immunised in their first week of life.

*How this study might affect research, practice or policy:* Detailed clinical data from the first season can guide further register-based and medical record studies of effectiveness, waning protection, breakthrough infections and outcomes in different patient groups, and inform programme design, including catch-up immunisation for healthy infants born before the season.

## INTRODUCTION

Respiratory syncytial virus (RSV) is a leading cause of lower respiratory tract infection (LRTI) and hospitalisation in infants worldwide, accounting for over 3 million annual hospitalisations in children under five, with the youngest infants at highest risk of severe outcomes^1,2^. In Sweden, RSV-associated mortality is low, but the virus causes a substantial, highly seasonal burden of hospital care, including respiratory support and paediatric intensive care, and severe outcomes occur frequently among previously healthy term-born infants, not only among those with known risk factors^3–5^.

Advances in RSV prevention offer new opportunities to protect infants in their first RSV season. Nirsevimab is an extended half-life monoclonal antibody targeting the RSV prefusion F protein that provides passive protection throughout an RSV season after a single dose^6^. Randomised trials have demonstrated substantial efficacy against medically attended RSV LRTI and RSV-associated hospitalisation, with a favourable safety profile^7–9^. Subsequent studies have confirmed high effectiveness in routine clinical practice^10–13^. In Sweden, nirsevimab was introduced in the 2025/26 RSV season for infants born from 10 September 2025 and for infants at high risk, without catch-up immunisation for infants born earlier^14,15^.

The population-level impact of nirsevimab immunisation programmes depends not only on individual-level effectiveness but also on how well they reach their target populations^16,17^. Programmes in Spain and Italy, several of which also immunised infants born before the season, have reported marked reductions in RSV-related hospitalisations, emergency department visits and intensive care admissions^18–21^. However, estimates have varied, and before-and-after comparisons are complicated by interseasonal variation in RSV activity, post-pandemic changes in respiratory virus epidemiology, and changes in testing and admission practices. As implementation strategies, coverage and healthcare organisation differ between countries, evidence from other settings cannot be translated directly to Sweden^22–24^. To our knowledge, this is the first study of the real-world impact of nirsevimab immunisation in Sweden.

We aimed (1) to compare the number of hospital episodes of RSV-associated acute respiratory tract infection (ARTI) among infants in the first nirsevimab immunisation season with those in the two preceding seasons; (2) to compare patient characteristics and the clinical course of RSV-positive and RSV-negative episodes between the study periods; and (3) to describe nirsevimab administration among hospitalised infants.

## METHODS

### Study design and setting

We conducted a retrospective, descriptive single-centre study at Queen Silvia Children’s Hospital in Gothenburg, Sweden’s largest paediatric hospital and part of Sahlgrenska University Hospital, which is the only hospital providing paediatric inpatient care for the city of Gothenburg and surrounding municipalities. The study covered two pre-implementation seasons (2023/24 and 2024/25) and the first nirsevimab immunisation season (2025/26), each defined as 1 September to 31 May.

In 2025/26, in accordance with national recommendations, nirsevimab was offered before discharge from the maternity ward to infants born from 10 September 2025 until the programme ended on 17 May 2026, and to infants younger than 12 months at high risk of severe RSV disease, including those born before 32 weeks of gestation or with specified chronic conditions. No catch-up dosing was offered to healthy infants born before 10 September, and nirsevimab was not offered to infants whose mothers had received RSV vaccination, which was available only on a self-pay basis^15,25^.

### Participants

Infants younger than 12 months admitted for ARTI through the hospital’s paediatric emergency department during a study season were included, irrespective of RSV testing or results. Potential participants were identified from admissions with a respiratory or related infectious discharge diagnosis (ICD-10-SE J00–J22, J40–J42, J44.0, J47, J85–J86, J90–J99, B34, B97, B99 and R06.0), and inclusion was assessed by review of electronic health records. Infants transferred from other hospitals or wards were not included. All qualifying hospitalisations were retained; infants could contribute several hospitalisations and seasons.

### Data collection and definitions

Data on demographic and birth characteristics, underlying medical conditions, clinical findings and triage category (West Coast System for Triage – Paediatric; WEST-P)^26^ at presentation, nirsevimab eligibility and administration, maternal RSV vaccination, RSV testing, treatment and clinical course were extracted from electronic health records. Missing, inconsistent or discordant data were checked against source records. Weekly numbers of laboratory-confirmed RSV cases of all ages in the Västra Götaland region, voluntarily reported by laboratories by week of specimen collection for weeks 40–20, were obtained from the Public Health Agency of Sweden^27^.

Infants born at 37+0 weeks or later with a birth weight of at least −2 standard deviations (SD) for gestational age were classified as born at term with normal birth weight. Other infants were classified by gestational age (32+0–36+6, 28+0–31+6 or 22+0–27+6 weeks) and as small (−3 to <−2 SD) or very small (<−3 SD) for gestational age, using the Swedish growth reference^28^. Underlying medical conditions were defined as pre-existing chronic conditions, such as congenital heart disease, chronic lung disease, or neurological, genetic or immunological disorders; prematurity alone was not included.

Each admission was a hospitalisation event; events in the same infant were combined into one clinical episode when readmission occurred within 7 days of discharge. An intervention or outcome was counted if recorded during any event of the episode. Length of stay was calculated as discharge date minus admission date plus one, and for episodes as the number of unique inpatient days.

RSV status was classified for each event from rapid antigen testing (RSV K-SeT, Coris BioConcept) and reverse-transcription polymerase chain reaction (RT-PCR)^29^. RT-PCR results took precedence; antigen results were used when RT-PCR was not performed, and events were classified as not tested only when neither test was performed. An episode was RSV-positive if any event was RSV-positive, RSV-negative if at least one event was negative and none was positive or indeterminate, and not tested if no event was tested; other combinations were indeterminate.

Nirsevimab exposure was classified for each event and, for episodes, at the index admission. Events were classified as exposed when nirsevimab had been administered at least 7 days before admission and as unexposed when it was administered later or not at all, including infants recorded as ineligible without documented administration; exposure was indeterminate when administration status or date was unknown^30^. Breakthrough episodes were RSV-positive episodes in 2025/26 in exposed infants.

Infants recorded as eligible in 2025/26 were also described at their first clinical episode of the season by RSV status and exposure, excluding infants with recorded maternal RSV vaccination, a first episode not classified as RSV-positive or RSV-negative, or unclassifiable exposure.

### Statistical analysis

Categorical variables are presented as counts and percentages among observations with known values, and continuous variables as medians with interquartile ranges (IQR). Unknown or missing values are reported in the table notes and were excluded from tests. The 2025/26 season was compared with the pooled pre-implementation seasons, with infants (once per season), hospitalisation events or clinical episodes as the analysis unit, treating observations as independent. Binary variables were compared using the chi-squared test with Yates’ correction or Fisher’s exact test when any expected count was below five; each gestational-age and birth-weight category was tested as yes versus no. Overall distributions of RSV testing pattern and triage category were compared using the chi-squared test without continuity correction, and continuous variables using the Wilcoxon rank-sum test. In sensitivity analyses, infants contributing to two seasons were excluded and, for events and episodes, only the first event or episode of each remaining infant was retained.

Season numbers of RSV-positive and RSV-negative episodes were described as weekly cumulative counts and compared as percentage differences with each pre-implementation season and their mean, and regional surveillance was summarised per season as the highest weekly rate and the total number of reported cases. Post hoc, 2025/26 was compared with the pre-implementation seasons for the number of RSV-positive episodes, using negative binomial regression of the three season counts (rate ratio with 95% CI), and for the proportion RSV-positive among tested episodes in infants (chi-squared test). Similarly, we assessed the change in the proportion RSV-positive regionally among individuals of any age tested by PCR^31^.

All tests were two-sided; p values were exploratory, unadjusted and rounded up to one significant figure, and p<0.05 was considered nominally significant. Analyses were performed in R 4.6.1 (R Foundation for Statistical Computing, Vienna, Austria).

### Patient and public involvement

Patients or the public were not involved in the design, conduct, reporting or dissemination plans of this research.

### Ethical considerations

The study was approved by the Swedish Ethical Review Authority (reference 2026-00750-01), and the requirement for informed consent was waived. All data were pseudonymised before analysis.

## RESULTS

### Participants and infant characteristics

Of 928 infants identified, 39 did not meet the inclusion criteria, leaving 889 infants with 1,001 hospitalisation events (flow chart, Supplementary Figure S1). Six infants were hospitalised in two seasons, giving 895 observations when each infant was counted once per season. The 1,001 events formed 957 clinical respiratory infection episodes.

Demographic and clinical characteristics were broadly similar across seasons (Table 1). In contrast, an underlying medical condition was more common among infants hospitalised in 2025/26 than in the pooled pre-implementation seasons (16% vs 9.4%; p=0.009). This difference persisted in the sensitivity analysis excluding the six infants hospitalised in two seasons (15% vs 9.1%; p=0.02). No other characteristic differed at the nominal significance level in either analysis (all p≥0.5).

**Table 1.** Demographic and baseline clinical characteristics by RSV season.

| **Characteristic** | **Category** | **2023/24<br>(n=375)** | **2024/25<br>(n=304)** | **2025/26<br>(n=216)** | **p** |
|---|---|---|---|---|---|
| Sex | Male | 206 (55) | 174 (57) | 121 (56) | >0.9 |
| Multiple pregnancy | Yes | 20 (5.4) | 7 (2.3) | 7 (3.2) | 0.8 [a] |
| Older siblings in household | Yes | 239 (71) | 224 (82) | 142 (78) | 0.6 [a] |
| Born at term with normal birth weight for gestational age | Yes | 327 (87) | 274 (90) | 190 (88) | >0.9 |
| Gestational age at birth, weeks | 32+0–36+6 | 32 (8.5) | 13 (4.3) | 13 (6.0) | 0.9 |
|  | 28+0–31+6 | 3 (0.8) | 6 (2.0) | 4 (1.9) | 0.6 |
|  | 22+0–27+6 | 5 (1.3) | 5 (1.6) | 4 (1.9) | 0.8 |
| Birth weight for gestational age | SGA (−3 to <−2 SD) | 12 (3.2) | 9 (3.0) | 9 (4.2) | 0.6 |
|  | Very SGA (<−3 SD) | 4 (1.1) | 3 (1.0) | 3 (1.4) | 0.8 |
| Underlying medical condition | Yes | 33 (8.8) | 31 (10) | 35 (16) | 0.009 |

Values are n (%). The analysis unit is the infant, counted once per season (895 observations from 889 infants). Percentages are calculated among infants with known status. P-values compare 2025/26 with the pooled pre-implementation seasons (Pearson's chi-squared test with Yates' continuity correction or Fisher's exact test; each gestational-age and birth-weight category tested as yes versus no) and are exploratory and unadjusted.
[a] Multiple pregnancy was unknown or missing for 8 infants (all in 2023/24), and older siblings in household for 38, 30 and 34 infants in 2023/24, 2024/25 and 2025/26, respectively; these infants were excluded from the corresponding percentages and tests.
SD, standard deviation; SGA, small for gestational age.

### RSV hospital episodes and regional RSV activity

RSV-positive clinical episodes were fewer in 2025/26 than in either pre-implementation season, whereas RSV-negative episodes were nearly unchanged (Figure 1). There were 157, 110 and 38 RSV-positive episodes in 2023/24, 2024/25 and 2025/26, respectively; the number in 2025/26 was 72% lower than the mean of the two pre-implementation seasons (134 episodes; rate ratio 0.28, 95% CI 0.18–0.45; p<0.001) and 65% lower than in 2024/25. The corresponding numbers of RSV-negative episodes were 176, 168 and 156, 9.3% lower in 2025/26 than the pre-implementation mean (172 episodes). In 2025/26, RSV-positive episodes were spread across the season rather than concentrated in a few months.

**Figure 1.**
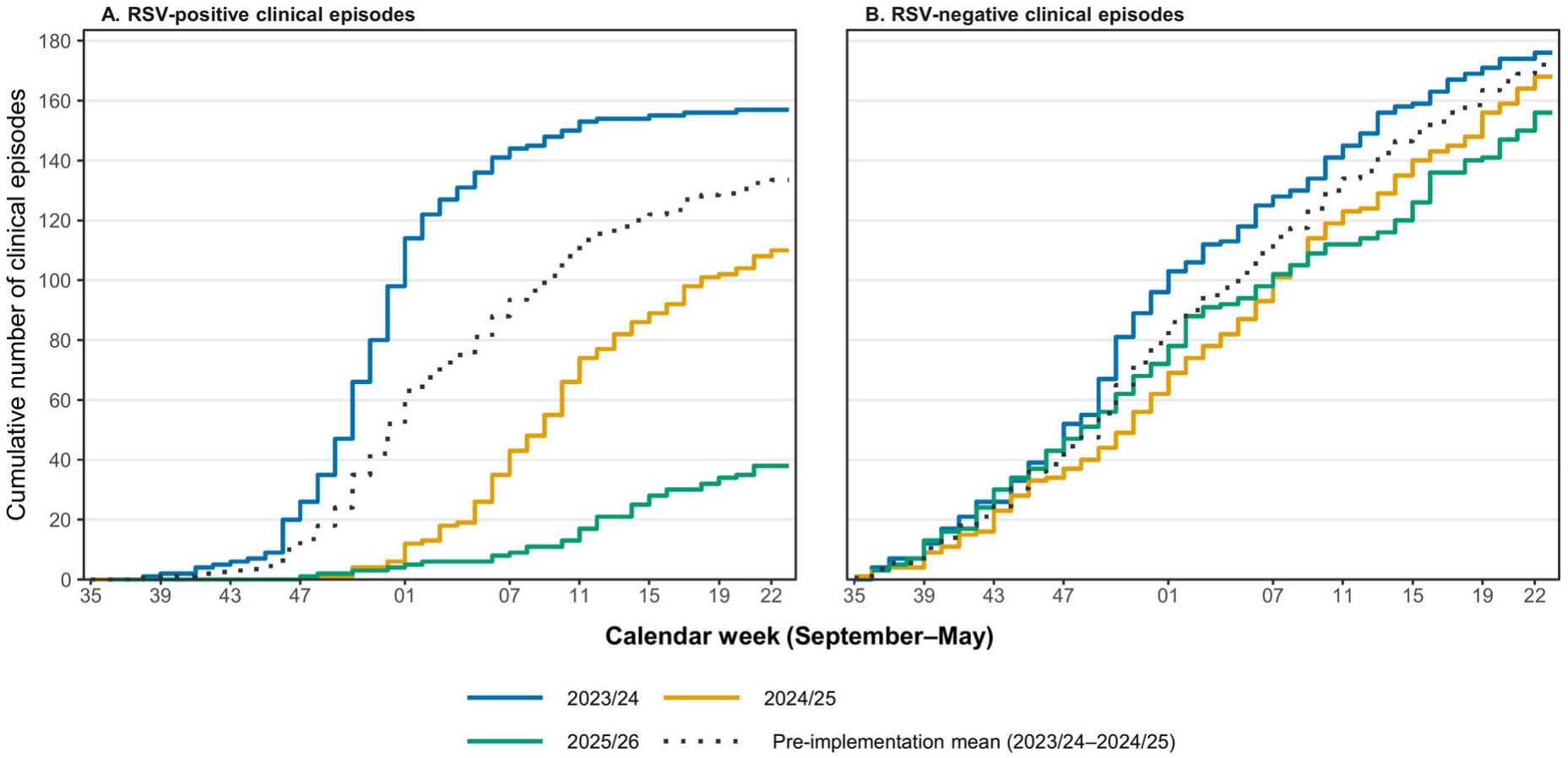
Cumulative RSV-positive (A) and RSV-negative (B) clinical episodes by calendar week in the 2023/24, 2024/25 and 2025/26 seasons. Step curves show the cumulative number of clinical episodes among infants younger than 12 months from 1 September to 31 May in each season, by RSV classification of the episode: an episode was RSV-positive if at least one of its hospitalisation events was RSV-positive, and RSV-negative as defined in Methods. Episodes not tested for RSV are not shown (70, 42 and 40 episodes per season). Both panels share the same y-axis. Each episode is counted in the calendar week (Monday–Sunday) of its start date, and each step shows the cumulative number through the end of that week; the first and last weeks of a season may be incomplete. The dotted curves show, for each week, the mean of the cumulative numbers in the two pre-implementation seasons (2023/24 and 2024/25); they are descriptive references, no statistical test was performed. Numerical data provided in online supplementary data file. RSV, respiratory syncytial virus.

RSV circulated regionally in all three seasons, including 2025/26 (Figure 2A). In 2025/26, RSV cases in the population increased later and remained high over several weeks, with the highest weekly rates in weeks 12–16 of 2026. The season total of reported cases (1,015) was 19% lower than the mean (1,260 cases) during the two pre-implementation seasons. Among tested episodes at the study hospital, the proportion RSV-positive fell from 44% before implementation to 20% in 2025/26 (p<0.001), and regionally among PCR-tested individuals from 4.8% to 4.1% (p<0.001; Supplementary Table S4).

**Figure 2.**
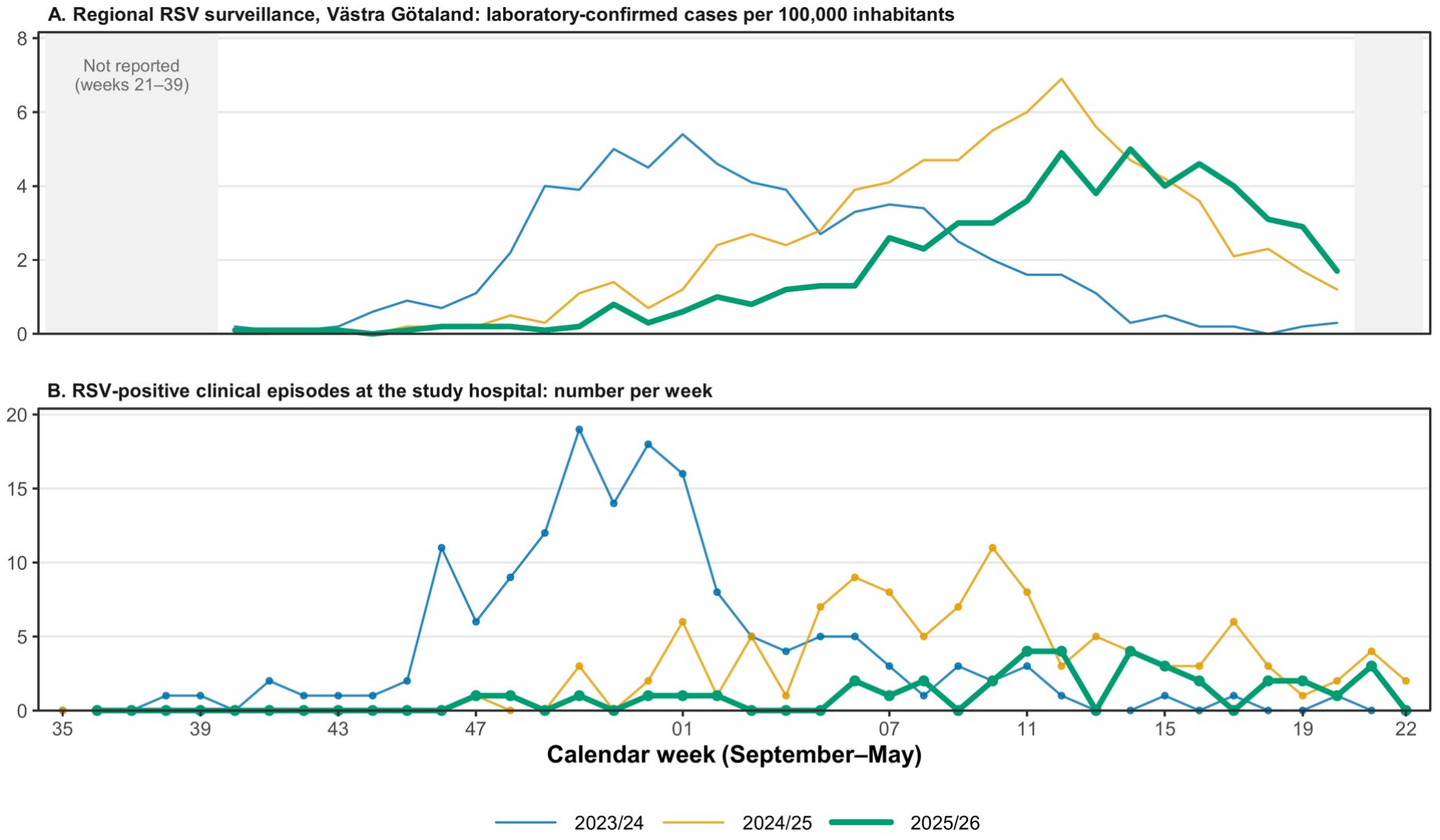
Weekly regional RSV surveillance (A) and RSV-positive clinical episodes at the study hospital (B) by calendar week in the 2023/24, 2024/25 and 2025/26 seasons. (A) Laboratory-confirmed RSV cases per 100,000 inhabitants in the Västra Götaland region, reported to the Public Health Agency of Sweden through voluntary laboratory reporting and assigned to the week of specimen collection; all reported cases, not stratified by age. Surveillance covers weeks 40–20 of each season; shaded weeks were not reported. (B) Number of RSV-positive clinical episodes among infants younger than 12 months, counted in the calendar week (Monday–Sunday) of the episode start date; an episode was RSV-positive if at least one of its hospitalisation events was RSV-positive. The first and last weeks of a season may be incomplete. Both panels share the same calendar-week axis, but the two series differ in population, age range and unit and are not directly comparable in magnitude. Surveillance data are preliminary (extracted 13 November 2026). No statistical test was performed. Numerical data provided in online supplementary data file. RSV, respiratory syncytial virus.

At the study hospital, weekly numbers of RSV-positive episodes increased in parallel with regional cases in the pre-implementation seasons but remained low throughout 2025/26, including the weeks of highest regional activity (Figure 2B).

### Nirsevimab administration, RSV testing and admission characteristics

Of the 216 infants hospitalised in 2025/26, 122 (56%) were recorded as eligible for nirsevimab, and 98 (80%) of these had received it, 95 (97%) of them at least 7 days before their first admission (Table 2). Parental refusal was the recorded reason for 20 of the 21 eligible infants without nirsevimab.

**Table 2.**
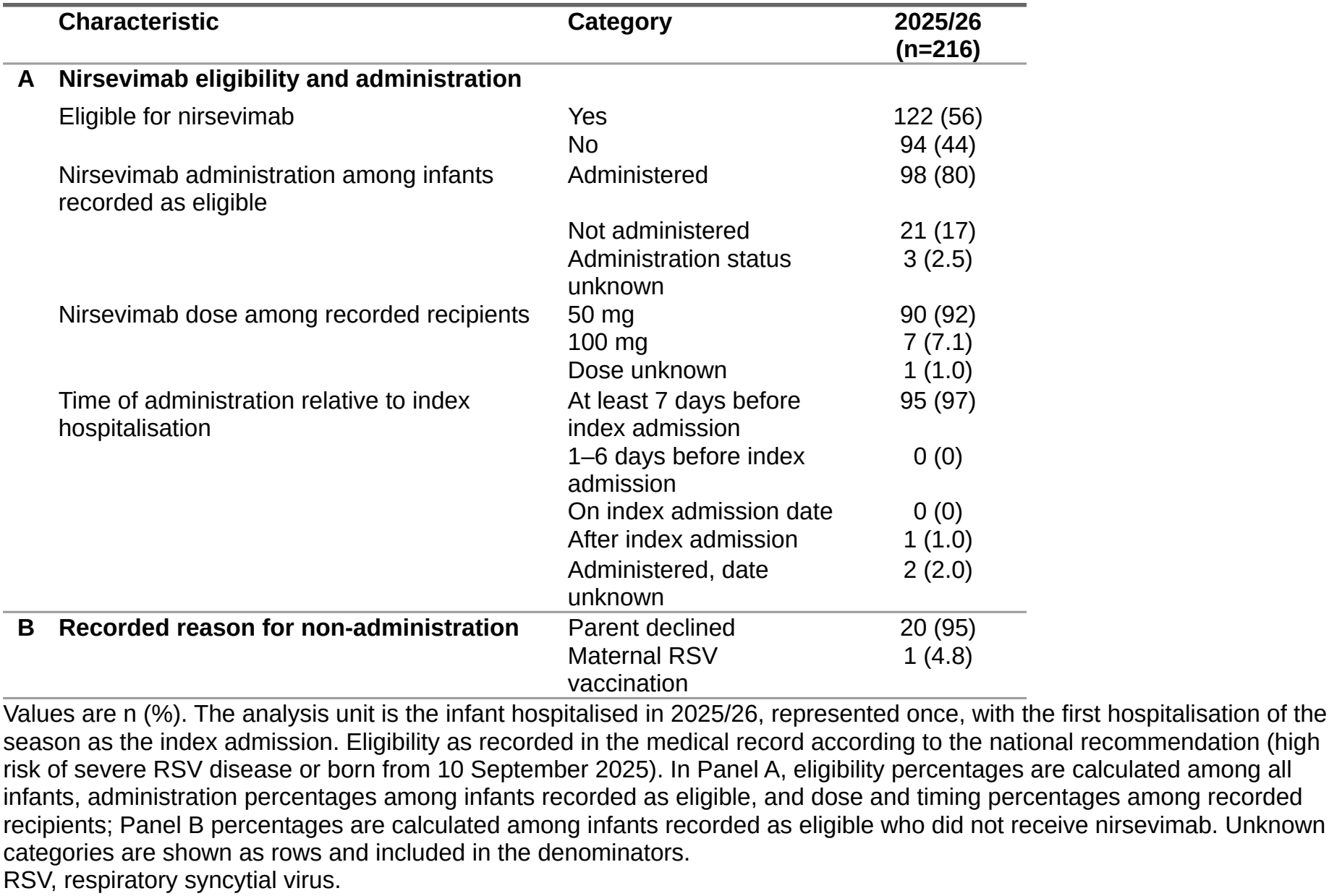
Nirsevimab eligibility and administration among infants hospitalised in 2025/26.

In 2025/26, 16% of hospitalisation events were RSV-positive, compared with 38% in the pooled pre-implementation seasons (p<0.001), whereas 67% vs 47% were RSV-negative (p<0.001). The proportion of events not tested for RSV was similar (18% vs 15%; p=0.5). Infants admitted in 2025/26 were older (median 82 vs 63 days; p<0.001), had a shorter symptom duration before admission (median 2 vs 3 days; p=0.03) and a lower heart rate (median 156 vs 162 beats/min; p<0.001). The triage distribution differed between periods (p<0.001), with more events triaged green (12% vs 3.0%) and fewer triaged red (9.7% vs 15%) in 2025/26 (Supplementary Table S1).

In the sensitivity analysis (211 vs 672 infants), the differences in RSV-positive classification (17% vs 37%; p<0.001), age (median 75 vs 60.5 days; p=0.02), heart rate (p<0.001) and triage distribution (p<0.001) remained, whereas the difference in symptom duration did not (p=0.2).

### Clinical course and nirsevimab recipients

Across all clinical episodes, supplemental oxygen was less common in 2025/26 than in the pooled pre-implementation seasons (25% vs 33%; p=0.02), and length of stay was slightly shorter, although the median was 2 days in both periods (p=0.04). RSV-positive episodes accounted for a smaller share (16% vs 37%) (Table 3, Panel A).

**Table 3.** Clinical course and management of clinical respiratory infection episodes by season and RSV classification.

|  | **Characteristic** | **Category** | **2023/24** | **2024/25** | **2025/26** | **p** |
|---|---|---|---|---|---|---|
| **A** | **All clinical respiratory infection episodes, regardless of RSV test status** |  |  |  |  |  |
|  | Clinical episodes | n | 403 | 320 | 234 |  |
|  | Nirsevimab administered ≥7 days before episode index admission | n (%) | — | — | 100 (43) |  |
|  | No nirsevimab administration ≥7 days before episode index admission | n (%) | — | — | 129 (55) |  |
|  | Total hospital length of stay, days | Median (IQR) | 2 (2–3) | 2 (2–4) | 2 (1–3) | 0.04 [a] |
|  | Total inpatient days across episodes | n | 1245 | 1174 | 683 |  |
|  | Oxygen treatment | n (%) | 129 (32) | 113 (35) | 58 (25) | 0.02 |
|  | High-flow nasal cannula | n (%) | 43 (11) | 42 (13) | 20 (8.5) | 0.3 |
|  | Nasogastric tube | n (%) | 84 (21) | 77 (24) | 42 (18) | 0.2 [b] |
|  | ICU admission | n (%) | 9 (2.2) | 12 (3.8) | 5 (2.1) | 0.7 |
|  | ICU length of stay, days | Median (IQR) | 7 (3–12) | 4 (3–5) | 6 (2–7) |  |
|  | Invasive ventilation | n (%) | 5 (1.2) | 8 (2.5) | 1 (0.4) | 0.3 |
|  | Antibiotic treatment | n (%) | 113 (28) | 129 (40) | 71 (30) | 0.5 |
|  | Concurrent bacterial infection | n (%) | 74 (18) | 78 (24) | 40 (17) | 0.3 [b] |
|  | Bacterial pneumonia | n | 13 | 22 | 8 |  |
|  | Acute otitis media | n | 51 | 48 | 24 |  |
|  | Sepsis | n | 0 | 2 | 1 |  |
|  | Urinary tract infection | n | 5 | 1 | 4 |  |
|  | Meningitis | n | 0 | 0 | 0 |  |
|  | Other bacterial infection | n | 5 | 6 | 4 |  |
| **B** | **RSV-positive episodes** |  |  |  |  |  |
|  | Clinical episodes | n | 157 | 110 | 38 |  |
|  | Nirsevimab administered ≥7 days before episode index admission | n (%) | — | — | 12 (32) |  |
|  | No nirsevimab administration ≥7 days before episode index admission | n (%) | — | — | 26 (68) |  |
|  | Total hospital length of stay, days | Median (IQR) | 3 (2–5) | 3 (2–6) | 3 (2–4) | 0.02 [a] |
|  | Total inpatient days across episodes | n | 705 | 504 | 113 |  |
|  | Oxygen treatment | n (%) | 97 (62) | 76 (69) | 18 (47) | 0.06 |
|  | High-flow nasal cannula | n (%) | 32 (20) | 30 (27) | 4 (11) | 0.2 |
|  | Nasogastric tube | n (%) | 66 (42) | 44 (40) | 7 (19) | 0.02 [b] |
|  | ICU admission | n (%) | 6 (3.8) | 8 (7.3) | 0 (0) | 0.3 |
|  | ICU length of stay, days | Median (IQR) | 10 (4–17) | 5 (4–6) | — |  |
|  | Invasive ventilation | n (%) | 4 (2.5) | 5 (4.5) | 0 (0) | 0.7 |
|  | Antibiotic treatment | n (%) | 61 (39) | 48 (44) | 19 (50) | 0.4 |
|  | Concurrent bacterial infection | n (%) | 50 (32) | 33 (30) | 15 (39) | 0.4 |
|  | Bacterial pneumonia | n | 8 | 10 | 4 |  |
|  | Acute otitis media | n | 40 | 21 | 10 |  |
|  | Sepsis | n | 0 | 1 | 0 |  |
|  | Urinary tract infection | n | 0 | 0 | 1 |  |
|  | Meningitis | n | 0 | 0 | 0 |  |
|  | Other bacterial infection | n | 2 | 2 | 0 |  |
| **C** | **RSV-negative episodes** |  |  |  |  |  |
|  | Clinical episodes | n | 176 | 168 | 156 |  |
|  | Nirsevimab administered ≥7 days before episode index admission | n (%) | — | — | 76 (49) |  |
|  | No nirsevimab administration ≥7 days before episode index admission | n (%) | — | — | 76 (49) |  |
|  | Total hospital length of stay, days | Median (IQR) | 2 (1–3) | 2 (2–4) | 2 (2–3) | 0.6 [a] |
|  | Total inpatient days across episodes | n | 412 | 593 | 484 |  |
|  | Oxygen treatment | n (%) | 28 (16) | 36 (21) | 39 (25) | 0.2 |
|  | High-flow nasal cannula | n (%) | 10 (5.7) | 12 (7.1) | 16 (10) | 0.2 |
|  | Nasogastric tube | n (%) | 16 (9.1) | 32 (19) | 33 (21) | 0.06 |
|  | ICU admission | n (%) | 3 (1.7) | 4 (2.4) | 5 (3.2) | 0.6 |
|  | ICU length of stay, days | Median (IQR) | 6 (4–6) | 3 (3–3) | 6 (2–7) |  |
|  | Invasive ventilation | n (%) | 1 (0.6) | 3 (1.8) | 1 (0.6) | >0.9 |
|  | Antibiotic treatment | n (%) | 44 (25) | 73 (43) | 46 (29) | 0.4 |
|  | Concurrent bacterial infection | n (%) | 18 (10) | 40 (24) | 23 (15) | 0.7 |
|  | Bacterial pneumonia | n | 3 | 12 | 4 |  |
|  | Acute otitis media | n | 9 | 22 | 13 |  |
|  | Sepsis | n | 0 | 1 | 1 |  |
|  | Urinary tract infection | n | 3 | 1 | 2 |  |
|  | Meningitis | n | 0 | 0 | 0 |  |
|  | Other bacterial infection | n | 3 | 4 | 4 |  |

Values are n (%) or median (interquartile range). The analysis unit is the clinical episode. Panel A includes all episodes; Panels B and C include RSV-positive and RSV-negative episodes, respectively. Percentages are calculated among episodes with known status; nirsevimab rows apply to 2025/26 and use all episodes in the panel as denominator. Nirsevimab exposure was indeterminate for 5 episodes in Panel A and 4 in Panel C. P-values compare 2025/26 with the pooled pre-implementation seasons (Pearson's chi-squared test with Yates' continuity correction or Fisher's exact test) and are exploratory and unadjusted. No p-value is reported for counts, 2025/26-only rows, ICU length of stay or bacterial infection types.
[a] Compared using the Wilcoxon rank-sum test.
[b] Nasogastric tube status was missing for 3 episodes (2 pre-implementation, 1 in 2025/26) and concurrent bacterial infection status for 1 pre-implementation episode.
ICU, intensive care unit; IQR, interquartile range; RSV, respiratory syncytial virus.

Among RSV-positive episodes (Panel B), tube feeding was less common in 2025/26 (19% vs 41%; p=0.02), and length of stay was slightly shorter, although the median was 3 days in both periods (p=0.02). None of the 38 RSV-positive episodes in 2025/26 required intensive care or invasive ventilation, compared with 14 (5.2%) and 9 (3.4%) of 267 episodes in the pre-implementation seasons (p=0.3 and p=0.7). Among RSV-negative episodes (Panel C), severity indicators were numerically more frequent in 2025/26, though not nominally significantly.

In the sensitivity analysis, the nominally significant differences in Panels A and B remained (all p≤0.02), and in Panel C tube feeding reached nominal significance (p=0.04).

Twelve of the 38 RSV-positive episodes in 2025/26 (32%) were breakthrough episodes, each in a different infant (Supplementary Table S2). All 12 infants had received nirsevimab within the first week of life, a median of 62 days (IQR 48–116) before the index admission; none had an underlying medical condition, and none required intensive care.

Of the 101 infants recorded as eligible for nirsevimab and analysed at their first clinical episode of 2025/26, 83 had received nirsevimab at least 7 days before the index admission (Supplementary Table S3). Sixteen were RSV-positive, 11 of whom had received nirsevimab at least 7 days before admission. None of the 16 was admitted to intensive care.

## DISCUSSION

To our knowledge, this is the first study of nirsevimab immunisation in Sweden, and we report that RSV-positive hospital episodes among infants were 72% fewer after its introduction than the mean of the two preceding seasons. In contrast, RSV-negative episodes were nearly unchanged. The magnitude of this decrease lies within the range reported after the first season of nirsevimab programmes elsewhere in Europe, from about 50–65% in hospital or regional series^32,33^ to around 80–85% in population-based evaluations^18,34^, although outcome definitions, age ranges, baselines and denominators differ.

RSV continued to circulate regionally throughout 2025/26, with a later peak. As the surveillance series includes all ages and depends on testing volume, it is not an independent measure of RSV activity in infants, but its timing, and the far smaller relative decrease (4.1% vs 4.8%) than in tested infants (20% vs 44%) argue against a markedly milder season as the main explanation.

The decrease occurred despite incomplete coverage. The programme did not include healthy infants born before 10 September 2025, and nearly half of the infants hospitalised for respiratory or related infections in 2025/26 (94 of 216) were not recorded as eligible. Whether extending eligibility to infants born before the season might further reduce hospital burden remains to be evaluated. Among admitted infants recorded as eligible, 80% had received nirsevimab. Because non-immunised infants are expected to be over-represented among those admitted, this proportion should not be interpreted as an estimate of programme coverage.

The stable number of RSV-negative episodes, an outcome not expected to be affected by nirsevimab, similarly suggests that the decrease was specific to RSV rather than a general change in admission practice or care-seeking^35^. As RSV-negative episodes may include false-negative antigen tests and depend on co-circulating viruses, this series is a descriptive comparison rather than a formal negative control.

With fewer RSV admissions among healthy term infants, infants with underlying medical conditions, who are admitted with a range of respiratory infections, accounted for a larger proportion of the remaining admissions. The older age at admission is consistent with the programme design and may partly explain the lower heart rate and the less urgent triage distribution, as normal vital-sign values decline during the first year of life.

No RSV-positive episode in 2025/26 required intensive care, compared with 14 of 267 (5.2%) before implementation, when RSV was a substantial burden on paediatric intensive care^3–5^. Together with less frequent tube feeding, and less supplemental oxygen across all episodes, this suggests that RSV hospital burden decreased in severity as well as in number, consistent with reports from Europe^10,36,37^. As fewer young, previously healthy infants were admitted after its introduction, part of this difference may reflect case mix.

Hospitalised breakthrough episodes were few and occurred in a relatively similar group: all 12 infants had received nirsevimab within the first week of life, ten were born at term with normal birth weight, and none had an underlying medical condition, in contrast to a study reporting a higher prevalence of prematurity and comorbidity in breakthrough infections^38^. All infants with known household information had older siblings, a recognised risk factor in Sweden for severe RSV disease^4^. Older siblings have also been associated with residual risk of RSV hospitalisation despite nirsevimab in an Italian birth cohort^39^. Five episodes were confirmed by rapid antigen test only; occasional misclassification cannot be excluded.

This study has limitations. First, although exposure data were available for admitted infants, the small number of non-immunised eligible infants did not allow a meaningful test-negative estimate of effectiveness; our findings therefore describe the change in hospital burden at the population level. Second, the pre-implementation seasons followed the pandemic-related disruption of RSV seasonality, and the decrease may partly reflect differences in season intensity and timing, which a model based on three season counts cannot fully capture. Third, changes in admission practice and maternal RSV vaccination, not included in the national programme and not recorded in national registers, could not be quantified and may have contributed. Fourth, RSV ascertainment relied on routine testing with variable use of RT-PCR and a rapid antigen test, and 13–17% of episodes were untested, which may have caused misclassification in all seasons. Fifth, with 38 RSV-positive episodes in 2025/26, the study had limited ability to detect differences in uncommon outcomes such as intensive care.

Studies linking registers of immunisation, maternal vaccination and hospital care, facilitated by mandatory RSV reporting in Sweden from 1 November 2026, could assess effectiveness, waning protection and programme design directly.

## CONCLUSIONS

RSV-positive hospital episodes among infants were substantially fewer in the first nirsevimab immunisation season, whereas RSV-negative episodes were largely unchanged and RSV continued to circulate regionally. This pattern suggests a decrease specific to RSV despite incomplete programme coverage, although the descriptive design cannot establish effectiveness.

## Acknowledgements

We thank Akademistatistik, University of Gothenburg, for statistical support.

## Contributors

AS conceived and planned the study, collected and prepared the data, performed the statistical analysis, interpreted the results and wrote the manuscript. KE supervised the study as principal investigator, contributed to the study planning, the analysis plan and the interpretation of the results, and critically revised the manuscript. ML, SV, SR and JS contributed to the interpretation of the results and critically reviewed and commented on the manuscript. All authors approved the final version of the manuscript. KE is the guarantor. Generative AI tools (Claude Opus 5.5, Anthropic) were used to assist with R coding and language editing, including spelling and grammar. All AI-assisted content was reviewed and revised by the authors, who take full responsibility for the final content.

## Patient consent for publication

Not applicable.

## Ethics approval

This study was approved by the Swedish Ethical Review Authority (reference 2026-00750-01). The requirement for informed consent was waived.

## Data availability statement

All data relevant to the study are included in the article or uploaded as supplementary information, including the numerical data underlying Figures 1 and 2. Individual-level data are not available, as sharing of pseudonymised medical record data is not permitted under the ethics approval and data protection legislation.

