## Supplementary Figure S1 and Tables S1-S4 for "Real-World Impact of Nirsevimab Immunisation in Its First Season in Sweden: A Retrospective Single-Centre Study of RSV-Associated Hospitalisations in Infants in Gothenburg"

#### Supplementary Figure S1. Participant flow chart

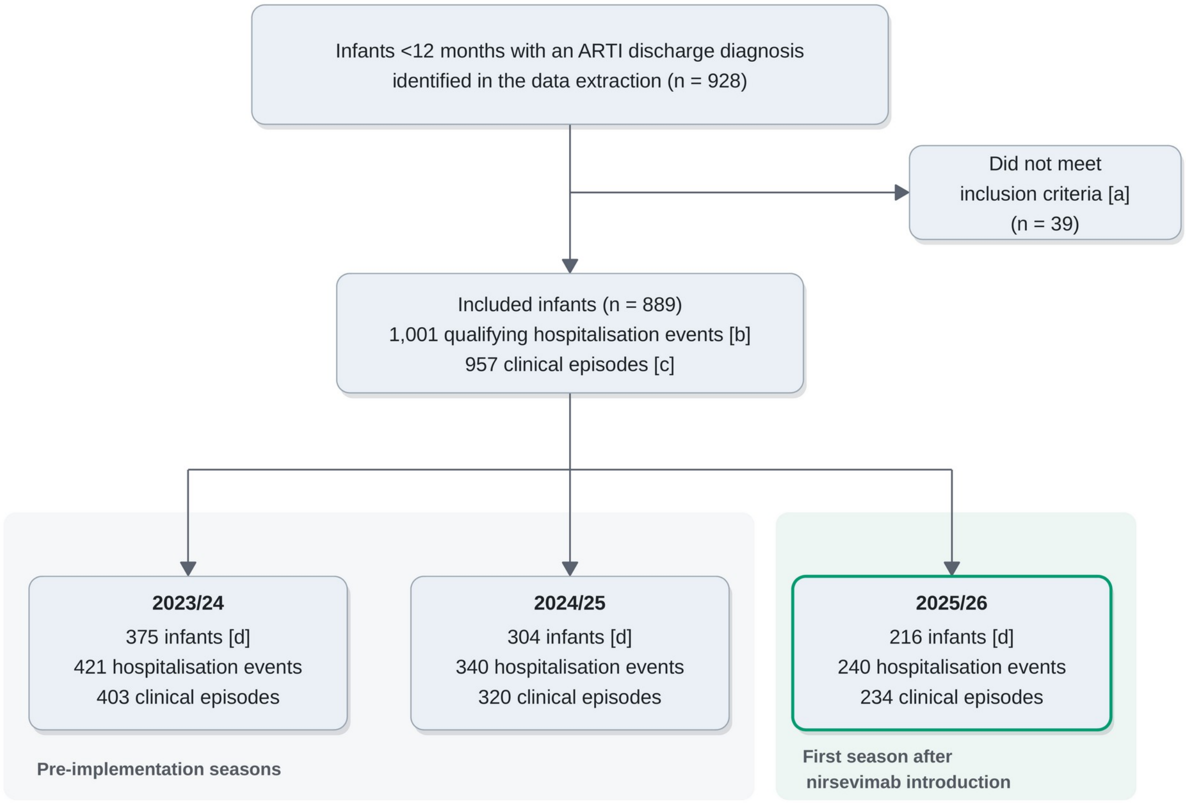



**Supplementary Figure S1. Infants, hospitalisation events and clinical episodes by season** (1 September–31 May).
[a] Not admitted through the study hospital's paediatric emergency department, or admission not for ARTI; the criterion was not recorded for each infant. [b] Excludes four hospitalisation records of included infants with admission before the season start. [c] Hospitalisations within 7 days after discharge combined into one episode. [d] Six infants contributed to two seasons (895 observations).

ARTI, acute respiratory tract infection.

### Supplementary Table S1. RSV testing, RSV classification and admission characteristics of hospitalisation events by season

| | Characteristic | Category | 2023/24 | 2024/25 | 2025/26 | p |
|---|---|---|---|---|---|---|
| **A** | **RSV testing and laboratory classification** | | | | | |
| | RSV antigen test performed | Yes | 309 (73) | 230 (68) | 164 (68) | 0.6 |
| | | No | 112 (27) | 110 (32) | 76 (32) | |
| | RT-PCR performed | Yes | 118 (28) | 161 (47) | 101 (42) | 0.2 |
| | | No | 303 (72) | 179 (53) | 139 (58) | |
| | RSV testing pattern | Both antigen and RT-PCR | 79 (19) | 94 (28) | 67 (28) | 0.2 [a] |
| | | Antigen only | 230 (55) | 136 (40) | 97 (40) | |
| | | RT-PCR only | 39 (9.3) | 67 (20) | 34 (14) | |
| | | Neither test performed | 73 (17) | 43 (13) | 42 (18) | |
| | Final RSV classification | RSV-positive | 167 (40) | 120 (35) | 38 (16) | <0.001 |
| | | RSV-negative | 181 (43) | 177 (52) | 160 (67) | <0.001 |
| | | Not tested | 73 (17) | 43 (13) | 42 (18) | 0.5 |
| **B** | **Hospital admission characteristics** | | | | | |
| | Hospitalisation events | n | 421 | 340 | 240 | |
| | Age at hospital admission, days | Median (IQR) | 62 (37–109) | 63 (29–140) | 82 (40–194) | <0.001 [b] |
| | Symptom duration before admission, days | Median (IQR) | 3 (1–5) | 3 (2–5) | 2 (1–4) | 0.03 [b] |
| | Respiratory rate at admission, breaths/min | Median (IQR) | 52 (45–62) | 53 (45–65) | 50 (42–60) | 0.08 [b] |
| | Oxygen saturation at admission, % | Median (IQR) | 97 (94–98) | 97 (94–98) | 97 (95–99) | 0.04 [b] |
| | Heart rate at admission, beats/min | Median (IQR) | 163 (149–176) | 161 (148–175) | 156 (142–170) | <0.001 [b] |
| | Temperature at admission, °C | Median (IQR) | 38.0 (37.5–38.6) | 38.0 (37.4–38.5) | 37.8 (37.4–38.3) | 0.07 [b] |
| | Triage category (WEST-P) | Green | 11 (3.0) | 9 (3.0) | 26 (12) | <0.001 [a] |
| | | Yellow | 112 (30) | 76 (25) | 63 (29) | |
| | | Orange | 204 (55) | 157 (52) | 106 (49) | |
| | | Red | 43 (12) | 61 (20) | 21 (9.7) | |

Values are n (%) or median (interquartile range). The analysis unit is the hospitalisation event; an infant could contribute more than one event. Percentages are calculated among events with known status. No event had an indeterminate RSV testing pattern or final RSV classification. P-values compare 2025/26 with the pooled pre-implementation seasons (Pearson's chi-squared test with Yates' continuity correction or Fisher's exact test) and are exploratory and unadjusted.

[a] P-values for RSV testing pattern and triage category compare the overall distribution (chi-squared test without continuity correction). Triage was unknown for 88 of 761 pre-implementation and 24 of 240 2025/26 events.

[b] Compared using the Wilcoxon rank-sum test. Values were missing for symptom duration in 7 events (5 pre-implementation, 2 in 2025/26), respiratory rate in 131 (103, 28), oxygen saturation in 10 (9, 1), heart rate in 19 (17, 2) and temperature in 56 (41, 15).

IQR, interquartile range; RSV, respiratory syncytial virus; RT-PCR, reverse transcription polymerase chain reaction; WEST-P, West Coast System for Triage – Paediatric.

**Supplementary Table S2. Characteristics and clinical course of RSV breakthrough episodes in the 2025/26 season**

| Characteristic | Category | Breakthrough episodes (n=12) |
| --- | --- | --- |
| Infants | n | 12 |
| **Infant characteristics** | | |
| Age at index admission, days | Median (IQR) | 62 (48–116) |
| Sex | Male | 7 (58) |
| Older siblings in household | Yes | 9 (100) [a] |
| Born at term with normal birth weight for gestational age | Yes | 10 (83) |
| Underlying medical condition | Yes | 0 (0) |
| Age at nirsevimab administration, days | Median (IQR) | 0 (0–1) |
| **Index admission** | | |
| Days from nirsevimab administration to index admission | Median (IQR) | 62 (48–116) |
| Triage category | Green | 0 (0) |
| | Yellow | 3 (25) |
| | Orange | 8 (67) |
| | Red | 1 (8.3) |
| RSV testing pattern | Both antigen and RT-PCR | 7 (58) |
| | Antigen only | 5 (42) |
| | RT-PCR only | 0 (0) |
| **Clinical course of the episode** | | |
| Oxygen treatment | Yes | 5 (42) |
| High-flow nasal cannula | Yes | 3 (25) |
| Nasogastric tube | Yes | 4 (33) |
| Concurrent bacterial infection | Yes | 2 (17) |
| ICU admission | Yes | 0 (0) |
| Total hospital length of stay, days | Median (IQR) | 2 (1–4) |

Values are n (%) or median (interquartile range). The analysis unit is the breakthrough episode (12 episodes in 12 infants). Percentages are calculated among episodes with known status. Age, timing, triage category and RSV testing pattern refer to the index admission; clinical course refers to any hospitalisation within the episode.

[a] Older siblings in household was unknown or missing for 3 episodes; these episodes were excluded from the corresponding percentage

ICU, intensive care unit; IQR, interquartile range; RSV, respiratory syncytial virus; RT-PCR, reverse transcription polymerase chain reaction.

**Supplementary Table S3. Characteristics and clinical course of infants recorded as eligible for nirsevimab, by RSV status and nirsevimab administration at the first clinical episode in the 2025/26 season**

| | | RSV-positive | | RSV-negative | |
|---|---|---|---|---|---|
| **Characteristic** | **Category** | **Nirsevimab ≥7 days before admission (n=11)** | **No nirsevimab ≥7 days before admission (n=5)** | **Nirsevimab ≥7 days before admission (n=72)** | **No nirsevimab ≥7 days before admission (n=13)** |
| **Infant characteristics** | | | | | |
| Age at index admission, days | Median (IQR) | 58 (47–100) | 94 (86–193) | 40 (27–81) | 26 (19–44) |
| Sex | Male | 6 (55) | 3 (60) | 38 (53) | 7 (54) |
| Born at term with normal birth weight for gestational age | Yes | 9 (82) | 5 (100) | 62 (86) | 11 (85) |
| Underlying medical condition | Yes | 0 (0) | 1 (20) | 7 (9.7) | 2 (15) |
| **Index admission** | | | | | |
| Days from nirsevimab administration to index admission | Median (IQR) | 57 (46–99) | — | 37 (24–75) | — |
| **Clinical course of the episode** | | | | | |
| Oxygen treatment | Yes | 4 (36) | 2 (40) | 16 (22) | 2 (15) |
| High-flow nasal cannula | Yes | 3 (27) | 0 (0) | 9 (13) | 1 (7.7) |
| Nasogastric tube | Yes | 4 (36) | 0 (0) | 14 (19) | 3 (23) |
| ICU admission | Yes | 0 (0) | 0 (0) | 3 (4.2) | 1 (7.7) |
| Total hospital length of stay, days | Median (IQR) | 2 (1–4) | 2 (1–3) | 2 (2–3) | 2 (1–2) |

Values are n (%) or median (interquartile range). The analysis unit is the infant recorded as eligible, represented by the first clinical episode of 2025/26. Of the 122 infants recorded as eligible, 21 were excluded (1 with recorded maternal RSV vaccination, 16 whose first episode was not RSV-positive or RSV-negative and 4 with unclassifiable nirsevimab timing), leaving 101. One infant with a breakthrough episode is not in the RSV-positive exposed column because the infant's first episode of the season was RSV-negative. Percentages are calculated among infants with known status.

Of the 18 infants without nirsevimab ≥7 days before admission, 17 had not received nirsevimab and 1 received it after the index admission. Days from administration are shown only for infants with nirsevimab ≥7 days before admission (—, not applicable).

Age and days from administration refer to the index admission; clinical course refers to any hospitalisation within the episode.

ICU, intensive care unit; IQR, interquartile range; RSV, respiratory syncytial virus.

### Supplementary Table S4. RSV-positive proportion among those tested at the study hospital and in regional surveillance by season

| | Characteristic | Category | 2023/24 | 2024/25 | 2025/26 | p |
| --- | --- | --- | --- | --- | --- | --- |
| **A** | **Infants younger than 12 months at the study hospital (clinical episodes)** | | | | | |
| | Clinical episodes tested for RSV | n | 333 | 278 | 194 | |
| | Final RSV classification | RSV-positive | 157 (47) | 110 (40) | 38 (20) | <0.001 |
| | | RSV-negative | 176 (53) | 168 (60) | 156 (80) | |
| **B** | **Västra Götaland region, all ages, weeks 40–20 (regional surveillance)** | | | | | |
| | Individuals tested by PCR | n | 24,533 | 28,472 | 24,627 | |
| | Laboratory-confirmed RSV cases | n (%) | 1,144 (4.7) | 1,375 (4.8) | 1,015 (4.1) | <0.001 |

Values are n or n (%). P-values compare 2025/26 with the pooled pre-implementation seasons (Pearson's chi-squared test with Yates' continuity correction); this analysis was added post hoc and is exploratory and unadjusted. Pooled 2023/24–2024/25: 267 of 611 tested episodes (44%) were RSV-positive at the study hospital and 2,519 of 53,005 PCR-tested individuals (4.8%) had laboratory-confirmed RSV in the region.

Panel A: the analysis unit is the clinical episode, classified as in Methods; percentages are calculated among episodes tested for RSV, and episodes not tested (70, 42 and 40 per season) are excluded.

Panel B: laboratory-confirmed RSV cases of all ages reported by week of specimen collection, and individuals tested by PCR, from the Public Health Agency of Sweden. The number tested is reported for SARS-CoV-2 and is used as the denominator for RSV, as specimens are analysed with multiplex PCR. Surveillance data are preliminary (cases extracted 13 November 2026, tested individuals 10 December 2026).

PCR, polymerase chain reaction; RSV, respiratory syncytial virus.

### Supplementary data file. Numerical data underlying Figures 1 and 2

Provided as a separate Excel file. The file contains the weekly values underlying Figure 1 (cumulative RSV-positive and RSV-negative clinical episodes, with the weekly counts and the pre-implementation mean) and Figure 2 (regional RSV surveillance in Västra Götaland as laboratory-confirmed cases and cases per 100,000 inhabitants, and RSV-positive clinical episodes at the study hospital), by ISO week and season, with a sheet of explanatory notes.
